# Stakeholders’ perspectives on current practices in the prevention and management of maternal anaemia in Nigeria: a qualitative study

**DOI:** 10.64898/2026.12.10.26370193

**Authors:** Omowumi Okedare, David Akeju, Temitope Durojaiye, Opeyemi Akinajo, Priscilla Olukiran, Temitope Oyinloye, Titilope Adeyemo, Aduragbemi Banke-Thomas, Bosede Afolabi, Mobolanle Balogun

**Affiliations:** Maternal and Reproductive Health (MRH) Collective, Lagos, Nigeria; Department of Sociology, Faculty of Social Sciences, University of Lagos, Lagos, Nigeria; Department of Obstetrics and Gynaecology, Lagos University Teaching Hospital, Idi-Araba, Lagos, Nigeria; Department of Obstetrics & Gynaecology, Faculty of Clinical Sciences, College of Medicine, University of Lagos, Lagos, Nigeria; Department of Haematology and Blood Transfusion, Faculty of Clinical Sciences, College of Medicine, University of Lagos, Lagos State, Nigeria; Faculty of Epidemiology and Population Health, London School of Hygiene and Tropical Medicine, London, UK; The Centre for Clinical Trials, Research, and Implementation Science (CCTRIS), University of Lagos, Idi-Araba, Lagos, Nigeria; Department of Community Health & Primary Care, Faculty of Clinical Sciences, College of Medicine, University of Lagos, Lagos, Nigeria

**Keywords:** anaemia, pregnant women, postpartum women, prevention, management, Nigeria

## Abstract

**Introduction:** Maternal anaemia affects one in three pregnant women globally and contributes significantly to maternal morbidity, poor birth outcomes and mortality. Approaches to its management in Nigeria are varied and fragmented, leading to unstandardised procedures that affect coverage and adherence, which vary widely across facilities, locations, and cultural groups. The study explored stakeholders’ perspectives on current practices in the prevention and management of maternal anaemia in Kaduna, Kano and Lagos States, Nigeria.

**Methodology:** This study used an exploratory qualitative phenomenological design. Guided by the information power model, we purposively sampled 16 stakeholders across all levels of care in the selected states, including policymakers from State and Federal Ministries of Health, health facility managers, researchers, skilled health personnel, and pregnant and postpartum women. Data were collected through key informant interviews and analysed using thematic analysis.

**Results:** We identified three themes and two sub-themes describing current practices in maternal anaemia management. Stakeholders reported that screening and health education are routine components of antenatal care (ANC), but their delivery is inconsistent. In addition, skilled health personnel, policymakers and researchers explained that tiered management of anaemia was guided by informal, practitioner-dependent protocols. Contextual and systemic barriers, including late ANC booking and cultural and religious beliefs, limited effective management. In most health facilities, prolonged turnaround time for routine packed cell volume results was a major systemic bottleneck that delayed management.

**Conclusion:** Screening practices for maternal anaemia varied across states and levels of care, and management of anaemia was practitioner-dependent. Efforts should focus on standardising screening and management protocols, and on using point-of-care tools to reduce delays in results. Strengthening adherence to recommended screening and management practices, promoting early ANC booking, and addressing cultural and religious barriers are essential to improving the prevention and management of maternal anaemia in Nigeria.

## INTRODUCTION

Maternal anaemia, defined as a haemoglobin concentration of less than 11g/dL during pregnancy and in the postpartum period, remains a major public health challenge globally [1]. According to available data, maternal anaemia affects one in three pregnant women globally and contributes significantly to maternal morbidity, poor birth outcomes and mortality [2,3]. Notably, the prevalence of maternal anaemia in Asia (42.5%) and Africa (43.0%) is higher than the global average (35.5%), with prevalence reaching 49.4% in West Africa (WHO, 2025). Analysis of the Demographic and Health Survey (DHS) data from 21 sub-Saharan African countries showed a pooled prevalence of 51.3% anaemia among pregnant women [4]. Iron and folate deficiencies are the leading causes of maternal anaemia, with others being endemic infections such as malaria, HIV, intestinal parasites, and nutritional inadequacies (Safiri et al., 2021; World Health Organization, 2023, UNICEF, 2024). Maternal anaemia is commonly linked to adverse pregnancy outcomes such as preeclampsia, postpartum haemorrhage, postpartum depression, and maternal mortality; it also leads to low birth weight, stillbirth, preterm delivery, and neonatal mortality [7,8].

In Nigeria, interventions for the prevention and management of maternal anaemia, such as iron and folic acid (IFA) supplementation, intermittent preventive treatment of malaria in pregnancy (IPTp), deworming and dietary counselling, are largely delivered through antenatal care (ANC) clinics (WHO, 2016). These multidimensional approaches involve different stakeholders whose roles shape intervention design and implementation [9,10]. The implementation of these preventive and management interventions is guided by national guidelines and clinical protocols that are periodically revised to reflect current evidence and practice. Specifically, the most recent National Guidelines for Antenatal Care and National Clinical Service Protocol for Obstetric and Neonatal Care in Nigeria recommend routine anaemia screening at ANC booking, with repeat screening between 28 and 32 weeks of gestation. Where feasible, additional screening is recommended at 36 weeks and whenever anaemia is clinically suspected. To assess treatment response, repeat screening is also recommended two to three weeks after completion of anaemia treatment [11,12].

Yet, coverage and adherence to guidelines vary across facilities, locations, and cultural groups [13], with half of pregnant women being anaemic [14]. Recent literature shows that gaps exist between policy and practice. On the one hand, practice is weakened by unstructured and fragmented policies on the management of maternal anaemia, while, on the other hand, sociocultural beliefs, resource constraints, and health systems capacity limit both patients and healthcare workers in complying with recommended treatment and management practices [10,15]. Despite these documented policy and implementation challenges, previous studies in Nigeria have largely focused on prevalence estimates and clinical outcomes [16,17], with limited attention to the perspectives of stakeholders involved in implementing maternal anaemia policies and practices within the health system. To address this gap, this study explored stakeholders’ perspectives on current practices in the prevention and management of maternal anaemia in Nigeria.

## METHODS

### Study design

This study utilised an exploratory qualitative phenomenological design (Creswell, 2018) to provide an in-depth understanding of the shared experiences of different stakeholders in the management of maternal anaemia. The study was part of an implementation research project - the Comprehensive Approach to the Prevention and Management of Maternal Anaemia (CAPREMAN), which aims to develop an evidence-based framework to guide clinical practice in the prevention and management of maternal anaemia in Nigerian health facilities. We reported this study in accordance with the Consolidated Criteria for Reporting Qualitative Research (COREQ) [18].

### Study setting

This study was conducted at CAPREMAN project sites in three Nigerian states – Kaduna and Kano, the two most populous states in the North-West and Lagos in the South-West [19]. CAPREMAN is implemented in 21 health facilities across these states, facilities, spanning primary, secondary and tertiary levels of care. Study sites were informed by the prevalence of maternal anaemia, which varies across the country due to differences in socioeconomic status, dietary habits, maternal literacy, and access to ANC [14]. Kano State has one of the highest burdens of maternal anaemia in Nigeria, with prevalence estimates reaching 80% in the second trimester [20], driven by high multiparity, early marriage, dietary iron deficiency, informal user fees, side-effect intolerance, misconceptions and late ANC presentation [21]. Prevalence in Kaduna State is moderate to high, ranging from 43% to 53.1% among women attending ANC, and is associated with nutritional gaps, malaria endemicity, and low socio-economic status [22]. Lagos State exhibits a relatively low-to-moderate prevalence, historically ranging between 14.5% and 46% in multicentre surveys [17,23]. Despite comparatively lower rates in Lagos State, low educational attainment, unemployment, low socioeconomic status, maternal body mass index, and high parity contribute to the burden of maternal anaemia [17,24]. Across Nigeria, suboptimal screening and management practices in health facilities further contribute to the persistent burden of maternal anaemia [10,25].

### Sampling and recruitment procedure

The participants, consisting of policymakers from State and Federal Ministries of Health, health facility managers (HFMs), researchers, skilled health personnel (SHPs), and pregnant and postpartum women, were purposively selected across all levels of healthcare – primary, secondary, and tertiary. To strengthen selection quality and participation, we relied on information power, emphasising data depth over fixed sample sizes and prioritising “information-rich” cases that yield comprehensive insights [26]. Given our narrow study aim and the specificity of our sample, we applied information power iteratively during sampling and reflexively during data collection, thereby enhancing breadth and nuance [26,27]. Altogether, this process enhanced participant quality, and the quality of our dialogue enriched our data. Those sampled included pregnant and postpartum women diagnosed with and treated for anaemia; various cadres of SHPs (nurses, midwives, consultant obstetricians and gynaecologists (O&G)) actively involved in providing antenatal care services; health facility managers, apex nurses, and heads of facility, who play leadership roles in healthcare facilities; policy makers from the Federal and State Ministries of Health involved in drafting and implementing policies for maternal health at the national and state levels; and researchers from teaching hospitals involved in teaching and research on maternal health.

The sampling and recruitment procedure ensured that participants were familiar with and knowledgeable about current prevention and management practices for maternal anaemia in their respective states and health facilities. Policymakers were recruited from the Ministries of Health after the research team wrote an official letter to the ministries explaining the purpose of the research. HFMs AND SHPs were selected by the facility focal persons, while researchers were identified through the investigators’ established networks. Pregnant and postpartum women were identified from the ANC and delivery ward by the facility focal persons. Participants were contacted through phone calls and/or e-mails, which explained the purpose of the research, obtained their consent to participate, and arranged a suitable time for the interviews [28].

### Data collection and transcription

Before commencing interviews, the interviewer provided a self-introduction and information about the study. Participants were also assured of anonymity and their right to withdraw from the interview at any point. Verbal consent was obtained from all participants following the Dominant Approach as propagated by Kaiser (2009). Data collection was conducted using semi-structured interview guides developed specifically for each stakeholder category: policymakers, HFM, SHP, researchers, pregnant and postpartum women. These guides contained questions addressing key research questions on screening, prevention and treatment practices, and referral pathways for maternal anaemia. In total, 16 key informant interviews were conducted face-to-face in interviewees’ offices or in a private space in a health facility, or virtually, at a time convenient for participants. All interviews were conducted between July and August 2025.

Three interviewers, DA, OO, and TD, with qualitative data collection skills, facilitated the interviews. In addition, interviews were conducted mainly in English, except in a case where they were conducted in Hausa. In this case, a facilitator proficient in written and spoken Hausa was assigned to conduct the interview. All interviews were audiotaped and took between 45 and 90 minutes to complete. Field notes and non-verbal cues were documented by a notetaker.

All audio-recorded interviews were transcribed verbatim by research assistants who received training in transcribing qualitative data. The interview conducted in Hausa was translated into English by the same research assistant who conducted the interview, because of the proficiency in both English and Hausa, and as such, we did not back-translate this transcript. To ensure the integrity and fidelity of this transcript, one of the research team members (DA), who is proficient in both languages, supervised the transcription process and validated the accuracy and integrity of the translated data.

### Data analysis

Data were coded using an inductive and deductive approach to generate initial codes, as exemplified by Li et al., (2024) and Nyirenda-Nyang’wa et al., (2023). Thematic analysis followed Braun and Clarke’s six steps: familiarisation with the data, coding, generating initial themes, reviewing themes, refining and defining themes, and report writing [32]. Three members of the research team, DA, OO, and TD, read all the transcripts several times to familiarise themselves with the data. The transcripts were then uploaded to Dedoose data analysis software for coding and analysis (SocioCultural Research Consultants, California, USA). Each team member coded all transcripts independently, after which the resulting code lists were compared and harmonised. Subsequently, similar codes were merged, and codes with related meanings were grouped into sub-themes. ORA and AB-T guided the iterative process of developing the final codes, sub-themes and themes.

## FINDINGS

Three main themes and four sub-themes emerged from the analysis. The three main themes are: (1) screening and health education are routine components of ANC, but their delivery is inconsistent (2) tiered management of anaemia guided by informal, practitioner-dependent protocols; and (3) contextual and systemic barriers limited effective maternal anaemia management.

### 1. Screening and health education are routine components of ANC, but their delivery is inconsistent

Participants identified two core practices for preventing maternal anaemia, namely, screening and health education during ANC. The findings relating to these core preventive practices are presented in the following subthemes.

#### 1.1. Screening is central to the early detection of maternal anaemia, but practices vary across facilities and states

SHPs, facility managers, and policymakers consistently described screening as essential for the early detection of maternal anaemia. Across all levels of care, Hb concentration measurement or packed cell volume (PCV) assessment was routinely conducted at the first ANC visit to establish a baseline, identify anaemia early, and guide subsequent prevention and management decisions. Screening at ANC booking was therefore described as a well-established practice and highly valued by health workers, as illustrated by the following account from a policymaker in Lagos State:

> *“When the patient comes in for her first antenatal in the State, we do the routine investigations…. part of the routine investigations is that you want to check for the patient’s PCV…you want to get the baseline so you can anticipate, you know, challenges along the way or mitigate it or prevent it, as the case may be.”* (Policymaker, MOH, Lagos)

However, the timing and frequency of repeat PCV or Hb testing during pregnancy varied across health facilities and states. Subsequent testing was generally prompted by clinical indications, rather than a stipulated schedule. In Kaduna and Kano, for instance, repeat tests for maternal anaemia were not routinely requested if the baseline PCV was within the normal range at booking; instead, the next screening was usually conducted when the woman presented in labour. A researcher who was also a consultant O&G in Kaduna described this practice as follows:

> *“PCV is a booking investigation. So, if for any reason anaemia is detected, it would call for repeat testing; or if the patient is deemed high risk, or if, per clinical evaluation, there’s a suspicion of anaemia, there would be a need for a repeat investigation. Otherwise, it’s not an investigation that we do at periodic intervals. The next time we would do it, if everything is fine, would be when the patient comes in labour”* (Researcher, Tertiary facility, Kaduna)

In contrast to the practices reported in Kaduna and Kano, participants in Lagos State indicated that maternal anaemia screening was routinely conducted every trimester to detect cases of anaemia that may develop after ANC booking and before labour. According to a health facility manager:

> *“….the second trimester they (pregnant women) still repeat it (PCV). Then, in the last trimester, two weeks before they go into labour, between 38 and 40 weeks of gestation, they carry out that screening too”* (Health facility manager, Tertiary facility, Lagos)

After delivery, participants reported that women undergo PCV screening to assess their blood levels and monitor health status before discharge from the health facility. Although postpartum PCV assessment was practised across different levels and types of facilities, its use varied. A health facility manager at a PHC in Kano confirmed that postpartum PCV checks are routine in their facility: *“After delivery, you do a PCV assessment to know that she is fit for discharge after delivery. It’s like routine.”* This account indicates that postpartum PCV screening is not limited to higher- level facilities. However, an SHP at a private facility in Lagos reported a different practice in which postpartum PCV screening was optional for women who had a vaginal delivery but compulsory for those who had a caesarean section. According to the SHP:

> *“We don’t necessarily do PCV if a woman had a normal delivery and her PCV when she came here was okay, and she didn’t lose so much blood; we don’t bother…. but for caesarean section, on the second day post-op, we will screen them.”* (SHP, Private facility, Lagos)

While screening practices differ by facility and state in timing and frequency, PCV assessment and Hb estimation were common methods across health facilities. Participants attributed the widespread use of these screening methods to the ease of conducting the tests and their wide availability. According to a policymaker from Lagos:

> *“It’s basically Hb or packed cell volume. It’s easier to measure haemoglobin concentration than packed cell volume, so either or both…. But the Hb estimation seems to be the easily accessible screening investigation for anaemia”* (Policymaker, MOH, Lagos)

#### 1.2. Health education is routine as part of ANC, but there are some delivery and component differences

Across states and all levels of care, including private hospitals, participants described health education as a routine component of ANC and an important strategy for preventing maternal anaemia. Usually led by nurses or midwives, these sessions included health talks, counselling on family planning, infection prevention and birth preparedness. According to the participants, health talks were a routine part of ANC activities covering preventive care, nutrition, and anaemia prevention, among other topics. A policymaker referred to this as a very clear practice in all health facilities:

> *“During ANC there is a section for health talk, and it is a routine activity…. They usually counsel them on proper nutrition and how they can prevent anaemia. I think that is the only thing that is a very clear practice in the state in all the health facilities, ranging from the PHCs to the secondary facilities, and the tertiary facilities”* (Policymaker, MOH, Kano)

Participants further reported that health talk provide information on adequate birth spacing and contraception. Policymakers and SHPs linked maternal anaemia and inadequate birth spacing, explaining that adequate intervals between pregnancies allow women to recover from the physiological demands and fatigue associated with a previous birth.

> *“You counsel people about family planning; it will reduce so many pregnancy complications. Because one of the reasons why anaemia is common, you see somebody can deliver now; after one year, she’s pregnant again. She has not recovered from the previous pregnancy, and now she’s pregnant again.… that woman will definitely have anaemia because she has not recovered from the previous delivery”* (Academician, Tertiary facility, Kano)

Some health facilities, particularly PHCs, integrated food demonstrations into ANC clinics to provide practical guidance on improving dietary intake during pregnancy. Led by nurses, midwives, or nutrition specialists at PHCs, these interactive sessions educate pregnant women on how to prepare nutritious meals using locally available resources to improve maternal and foetal health. The relevance of this approach was underscored by an academician/researcher from Kano who noted that, “*most cases of anaemia are nutritional, and the prevailing social and economic condition affects access to balanced meals.”* A facility manager from a PHC in Kaduna explained that:

> *“We actually do food demonstrations over here…. and it’s just to enlighten the women that with the little available resources in their home, they can have a well-balanced meal. And then we go so far as to tell them how to even prepare these vegetables and foods rich in iron and folate. Not only iron and folate, but also other nutrients that will be of benefit to them.”* (Facility manager, PHC, Kaduna)

The use of food demonstration in Kaduna State was corroborated by a facility manager at a PHC in Kano State, where dietitians were engaged to demonstrate how pregnant women could prepare simple, affordable, and nutritious meals.

### 2. Tiered management of anaemia guided by informal, practitioner-dependent protocols

Participants described maternal anaemia treatment as tiered, with the complexity of care aligned with the capacity of each level of the healthcare system. However, management of maternal anaemia was not guided by a common protocol, leading to fragmented practices across facilities and states. According to the HFM at a PHC in Kano, regarding the protocol for the management of anaemia, she said, *“We don’t have a formal or written guideline. There are only two doctors present here…. it depends on who is seeing the patient; he has his own guideline that he follows.”*

In contrast, a researcher who is also an O&G consultant at a tertiary facility in Kaduna described using a departmental protocol to guide the management of maternal anaemia:

> *“Clinically, as doctors, we know what is mild, moderate, severe, and we know that once you have severe anaemia, we tend to give blood. So, there’s no official document, but we have a guide in the department, in our protocol book that guides us in the management of anaemia in pregnancy…. in obstetrics and gynaecology so that is what we do.” (Researcher, Tertiary facility, Kaduna)*

Facility managers and SHPs reported that treatment for maternal anaemia varied according to its severity and by the level of care. Across facilities, mild to moderate anaemia was mainly managed with oral iron and folic acid supplementation. At the PHC level, women with severe anaemia were referred to higher-level facilities for blood transfusions and other specialised care. A facility manager at a PHC in Kaduna described this approach as:

> *“Anything within the mild to moderate, we place the women on the IFA or the MMS, and then we can actually decide to increase the dosage for the fersolate [ferrous sulphate] instead of possibly once a day, because the rule is one tablet per day, we make it bd [twice daily] while the folic acid is just one tab (tablet)…. practically that is what we do in primary healthcare centre, but once it’s less than 7 g/dl we don’t keep, we refer to the secondary facility where possibly blood transfusion will be the next option.” (Facility manager, PHC, Kaduna)*

### 3. Contextual and systemic barriers limited effective maternal anaemia management

Across all facilities, policymakers, facility managers and SHPs identified several contextual and systemic barriers that limit the effectiveness of current prevention and management practices for maternal anaemia, despite the availability of interventions such as iron supplementation.

Late ANC booking emerged as a significant barrier to the early detection and management of maternal anaemia. Most SHPs and policymakers reported that many pregnant women do not present to health facilities early enough to access care. This delayed health-seeking behaviour was identified as a missed opportunity for timely screening and intervention at a stage when there is sufficient time to prevent or manage maternal anaemia before labour and childbirth.

> *“Unfortunately, most of our women do not book early enough when we could have enough time, ample time for us to intervene. And by intervention, I mean the simplest of interventions, which is ensuring that the patient takes haematinics as and when due so that she can build up her haemoglobin in anticipation of the challenges of labour and childbirth”* (SHP, Tertiary facility, Kaduna)

In addition to late ANC booking, participants highlighted women’s limited engagement with ANC services as another barrier, especially in northern Nigeria. A health facility manager at a PHC in Kaduna State noted that pregnant women often did not perceive the PCV test as important, resulting in many attending ANC without a baseline measurement, while others registered for ANC but failed to return for subsequent visits. According to the participant, this pattern of limited follow-up opportunities not only undermined early detection of anaemia and continued monitoring but also reduced opportunities for timely intervention.

> *“One of the barriers we do have is that the women feel it’s not important to do this investigation. Some of them will come for ANC, possibly five or six visits, but they won’t do any investigations, and then you will counsel and counsel… but some, again, will only come and book and then will not come back till possibly when they go into labour. So, these are just our barriers.”* (Facility manager, PHC, Kaduna)

Cultural and religious practices were identified as another major constraint in the management of maternal anaemia. According to policymakers, SHPs, facility managers and researchers, cultural and religious beliefs sometimes lead women or their family members to refuse or discourage blood transfusion, even in emergencies when they are indicated. These beliefs pose a considerable challenge to the clinical management of severe anaemia. A policymaker from Kaduna said:

> *“Well, I will say there are religious practices, but sometimes they are cultural practices. From the religious practices I know, there are some specific sects, like Jehovah’s Witnesses, who have this aversion to blood transfusion…. Sometimes, we have people who, based on their beliefs, think that a woman should not receive somebody’s blood; there are some traditional beliefs that the blood will affect her child”* (Policymaker, MOH, Kaduna)

Concerns about safety and side effects were commonly cited as reasons for this reluctance. As a researcher from a tertiary health facility in Kano explained, “T*here are some people who don’t like blood transfusion because they are scared, they are afraid of having an infection, HIV or what have you.*” SHPs in northern Nigeria also described a common cultural practice related to birth preparedness; families prioritised improving the home environment for the child and mother over adequate nutrition for the mother. SHPs reported that financial and material investments were usually directed toward making the family environment ‘appropriate’ and ‘conducive’ for the child, at the expense of the health, growth, and well-being of the mother and her unborn child before delivery. According to a facility manager at a PHC in Kano, this practice does indeed compromise the quality of care for women.

Beyond late ANC booking and cultural and religious beliefs, participants identified systemic issues across all levels of care that affected the timely delivery of maternal anaemia care. In most health facilities, the prolonged turnaround times for routine PCV testing were reported as a major delay. According to the SHPs, expectant mothers were frequently subjected to a fragmented workflow that required queuing separately for blood sample collection, waiting extended periods for laboratory personnel to batch and centrifuge samples, further waiting for physical result slips to be signed, and re-joining the clinical queue to see a doctor or midwife. This cumulative delay, often extending facility visits to several hours or an entire day, causes severe physical fatigue, impedes timely clinical decision-making, and sometimes directly impacts SHP.

> *“The turnaround time for the investigation and even the difficulty with accessing the investigation…. I’ve had a situation where I had to wait for several hours after my clinic is over because I insist on having the packed cell volume so that I can take a decision for a patient. You can see that she may be in severity and may warrant admission and intervention, and it’s taking such a long time for me to get a packed cell volume for the patient”* (SHP, Tertiary facility, Kaduna)

Limited blood availability in blood banks was reported as another systemic barrier to the management of severe anaemia. Participants in Kano and Kaduna described that emergency situations requiring blood transfusion for the management of maternal anaemia became challenging because blood banks were short of blood. This constraint was further compounded by the public’s and family members’ unwillingness to donate blood, and cost of blood:

> *“If you need to transfuse, getting blood is always a problem and… the blood also costs money.… there’s usually scarcity of blood especially in the teaching hospital…. So, these are obstacles to getting blood for transfusion”* (Researcher, Tertiary facility, Kaduna)

## DISCUSSION

This study explored stakeholders’ perspectives on the prevention and management of maternal anaemia across health facilities in three geographically and culturally diverse states in Nigeria. Our findings showed that screening for maternal anaemia and health education are key preventive measures, although the timing and frequency of screening varied across health facilities and states. Management of maternal anaemia was tiered by severity, but practices were not guided by a common protocol. Furthermore, cultural and religious beliefs, late ANC booking, and health-system barriers constrained the effective delivery of preventive and management interventions.

In our study, screening for maternal anaemia using PCV or Hb estimation at the ANC booking visit was the standard practice across all levels of care, consistent with WHO recommendations [33,34] and national guidelines [11,12]. Screening at ANC entry helps detect covert maternal anaemia that may not be clinically apparent and enables timely intervention to prevent or reduce adverse maternal and foetal outcomes. However, the timing and frequency of subsequent screening differed across facilities and states. This variation may reflect constraints in human resource capacity, equipment availability, cost and a lack of a dedicated maternal anaemia protocol for use across facilities [25]. Such inconsistency in current practices limits opportunities for timely detection and management of maternal anaemia.

Beyond screening, our study showed that health talks delivered during ANC were the widely and consistently reported strategy for preventing maternal anaemia across all levels of care. These structured, facility-based sessions typically address nutritional counselling, the importance of oral iron supplementation and adherence to prescribed medication, malaria prevention, regular ANC attendance, birth preparedness and family planning [35]. In addition to communicating these preventive measures, health talks during ANC provide an opportunity to address harmful sociocultural beliefs and practices that adversely affect pregnancy and childbirth [36]. Some facilities, particularly PHCs, supplemented health talks with food demonstration sessions, teaching women how to prepare nutritionally adequate meals using affordable and locally available foods. This turns nutritional counselling into practical behaviour change, and conducting food demonstration at ANC and PHC centres is a Federal Government recommendation to reduce malnutrition among pregnant and lactating women [37,38].

While screening and health education were central to prevention, the management of established maternal anaemia followed a tiered approach based on anaemia severity and level of care. However, management was guided by informal, practitioner-dependent protocols, leading to different practices even within the same health facility. The lack of a harmonised protocol may undermine consistency of care. Women with the same severity of anaemia may receive different care depending on the facility and the attending SHP, potentially increasing the risk of delayed escalation and inequitable care. Possible contributors to this variation include the co-existence of multiple guidelines, limited dissemination of and training on national guidelines, and weak supervision and audit [39,40]. These factors were not examined directly in our study and require further investigation.

In addition to variation in clinical practice, contextual and systemic barriers limited the effective management of maternal anaemia. Participants described several factors that influenced women’s acceptance of blood transfusion, including cultural and religious beliefs and concerns about the safety and source of donated blood. Participants reported that women and families sometimes believed that receiving another person’s blood could affect the mother or her child, while others feared infections from unsafe blood or held religious objections to transfusion. Access was further constrained by the cost of transfusion, and a decline in voluntary blood donors. In many instances, family members were reluctant to donate blood for fear that screening might reveal an undiagnosed infection such as HIV. These findings are consistent with studies in Nigeria and other African countries, which have reported similar barriers, including pregnant women’s fear of contracting infections, receiving blood from unknown sources, misconceptions about blood transfusion, the cost of blood, scarcity of voluntary blood donors, and unwillingness of family members to donate [41–44].

Furthermore, late ANC booking emerged in this study as a major barrier limiting timely screening and intervention. Delayed initiation of ANC reduces opportunities for early assessment of haemoglobin levels and the timely prevention and management of maternal anaemia, with potential effects such as postpartum haemorrhage, preterm birth and low birth weight [45]. This finding reflects the broader national context, as the 2024 Nigeria Demographic and Health Survey reported that only 18% of women initiated ANC during the first trimester [14]. Consistent with this national pattern, studies in other SSA countries have similarly documented that many women begin ANC in the second or third trimester [46,47]. Addressing late booking therefore requires community engagement alongside facilities-based efforts. Involving husbands, religious and community leaders and community health workers could promote early ANC attendance and, in turn, facilitate the timely initiation of preventive supplementation and adherence to interventions [48,49].

At the health system level, SHPs described long waiting times for laboratory results, including PCV as a barrier to effective maternal anaemia management. Such delays have been attributed to inadequate staffing and equipment in laboratories [50] and may hinder timely clinical decision-making, treatment initiation, increasing the risk of deterioration among women with severe anaemia while awaiting results [51]. Additionally, delays may contribute to dissatisfaction with ANC services and missed follow-up visits [50,52,53]. Point-of-care haemoglobin testing could shorten the time to treatment decisions for anaemia, although its implementation requires investment in devices, training, quality control and consumables [51,54]. In the short term, lower cost measures, such as monitoring laboratory turnaround times and establishing reliable systems for communicating results to clinicians and patients may be feasible [55]. Longer term efforts require sustained investment in laboratory infrastructure, staffing and equipment to address underlying health system constraints [56]. The effect of these measures on the management of maternal anaemia and ANC attendance needs to be further evaluated.

### Implications for practice, policy, and future research

The findings of this study provide actionable insights for strengthening maternal anaemia management in Nigeria. Variation in screening frequency across facilities and states highlights the need to standardise anaemia screening during pregnancy and the postpartum period, prioritising adherence to recommended intervals. Point-of-care haemoglobin testing could reduce delays in routine PCV results, particularly in resource-constrained settings [57]. Adopting this approach should be supported by provisions of devices and consumables, staff training and quality assurance. Given the variation in treatment practice across facilities, co-developing a standardised maternal anaemia protocol adapted to local contexts and levels of care could harmonise practice across facilities [21].

Addressing the contextual and systemic barriers limiting effective maternal anaemia management will require community engagement, clinical alternatives and a stronger blood supply system. Targeted advocacy and community education on early ANC booking, blood donation and transfusion are needed to tackle misconceptions and encourage voluntary donation. Evidence suggests that intravenous iron therapy (e.g., ferric carboxymaltose) may reduce reliance on transfusion when given early to clinically stable women with moderate-to-severe anaemia, although its use depends on facilities’ ability to administer it safely [58,59]. Alongside these efforts, strengthening blood supply and referral pathways is essential to improve access to blood for women with severe anaemia.

Food demonstration is a contextually appropriate approach to addressing nutritional anaemia in low-resource settings, where most cases of anaemia are due to nutritional deficiencies [5,60,61] Institutionalising food demonstration sessions in ANC clinics could strengthen routine health education by shifting maternal nutrition programming from passive, didactic health talks to active, experiential Social and Behaviour Change Communication (SBCC) [62,63]. Such sessions may be especially useful for women who lack the knowledge to prepare nutritionally adequate meals using locally available foods. Furthermore, improving providers’ communication skills and developing culturally relevant educational materials could build trust and enhance adherence to IFA supplementation and dietary recommendations.

Future research should build on these findings in several ways. First, studies should explore the barriers and facilitators to implementing evidence-based anaemia guidelines among SHPs, including how workload, diagnostic capacity and blood availability shape screening and treatment decisions, to inform a standardised protocol that is acceptable and feasible in practice. Second, research should include other stakeholders such as partners, key family decision-makers, community and religious leaders, whom our participants identified as influencing acceptance of transfusion and willingness to donate blood. Their perspectives would clarify how cultural and religious belief and concerns about safety and source of donated blood shape decisions, and which strategies could address these concerns. Third, intervention studies should test the practice changes suggested by our findings, including point-of-care haemoglobin testing to reduce diagnostic delays and food demonstrations within ANC. Fourth, implementation studies could assess protocol adherence, consistency of care across different levels of care, transfusion acceptance, alongside feasibility, acceptability, cost and equity

### Strengths and limitations

A primary strength of this study is its multi-stakeholder design, capturing perspectives from policymakers, providers and beneficiaries across all levels of care and in multiple states. In maternal and child health implementation science across SSA, engaging end-users alongside health system actors provides a critical ecological framework for mapping real-world clinical behaviour, structural bottlenecks, and care-seeking decision-making [64,65]. Furthermore, employing a qualitative methodology generated nuanced, contextually grounded insights into socio-cultural norms, provider-patient interactions, and systemic health system constraints, subtle dynamics that structured quantitative instruments often mask or compress into aggregated metrics[66,67]. The use of information power in selecting our participants, independent coding by three researchers, and reflexivity strengthened the study’s methodological rigour. The diversity of participants and settings may also support the transferability of our findings to similar contexts [26].

Nevertheless, this study has some limitations. Our findings reflected stakeholders’ perspectives and reported practice rather than observed care, making the findings susceptible to recall and social desirability bias. Nigeria’s maternal healthcare landscape is marked by profound socio-ecological and structural heterogeneity, with sharp disparities in health workforce density, infrastructure capacity, and service readiness between the northern and southern geopolitical zones (Okereke et al., 2013). Localised resource constraints, regional variations in facility funding, and differing cultural care-seeking behaviours may limit transferability to settings that are not adequately represented, particularly severely under-resourced rural PHCs. Additionally, this study did not explore the views of partners and family decision-makers, even though they were identified as influential in decisions about transfusion and blood donation. The perspectives of these stakeholders may differ from those reported in this study. Future research could address these gaps by triangulating interview findings with observation or record review to strengthen the evidence base.

## CONCLUSION

This study explored stakeholders’ perspectives on current management practices for maternal anaemia. The findings revealed variations across facilities and states, highlighting the lack of a common protocol and barriers to implementing current management practices. Although, evidence-based interventions were reportedly available as part of routine ANC, gaps in implementation remained. Addressing these gaps requires standardising repeat Hb screening; strengthening and expanding health education and food demonstration; and ensuring the availability of point-of-care tools, iron and folic acid supplementation, IV iron and safe blood products. Furthermore, at the community level, culturally sensitive health education and engagement with community stakeholders should complement facility-based interventions to promote early ANC attendance, improve adherence to interventions and address cultural and religious beliefs surrounding blood transfusion.

## Data Availability

The interview transcripts generated and analysed for this study are not publicly available because of ethical restrictions. Participants did not consent to public release of their full transcript, and the small sample size and context-specific details create a risk of re-identification. The minimal dataset supporting the findings is provided within the manuscript, and quotes have been de-identified to protect respondents' personal information. Request for access to additional de-identified data may be directed to The Centre for Clinical Trials, Research and Implementation Science (CCTRIS), Idi-Araba, Lagos, Nigeria.

## Acknowledgements

We are grateful to the facility focal persons who assisted in identifying respondents from the facilities, to all respondents who participated in the research, and to our research assistants (Aliyu Mande, Judith Amos, Mustapha Ibrahim, Omotayo Abisola and Priscilla Aku) who supported the transcription of all interviews.

